# Provider costs of BPaL/L for Drug-resistant tuberculosis in South Africa: estimates for primary health care versus hospital-based care

**DOI:** 10.64898/2026.12.09.26370107

**Authors:** Khumo Modiba, Kamban Hirasen, Pauline Howell, Lumka Ntloko, Gesine Meyer-Rath

## Abstract

In 2023, South Africa implemented the Rifampicin-resistant Tuberculosis (RR-TB) clinical guidelines for the treatment of RR, multi-drug resistance (MDR), and pre-extensive drug resistance Tuberculosis (XDR-TB) replacing longer regimens with a 6-month BPaL/L regimen (bedaquiline, pretomanid, linezolid, and levofloxacin). To better inform budgeting and resource allocation for drug-resistant TB (DR-TB) under the new clinical guidelines, we set out to estimate the average provider cost per client completing BPaL/L under two care pathways: 1) as an outpatient at a primary healthcare (PHC) facility or a hospital’s TB focal point; and 2) inpatient initiation at a hospital followed by outpatient treatment continuation at PHC or at a TB focal point. Costs were estimated from a public-provider perspective using a normative (i.e. guideline-based) and, where feasible, a positive (i.e. observed routine-practice) costing approach. Resource use data were collected from the RR-TB clinical guidelines, the national electronic DR-TB register (EDRWeb), and stakeholder interviews, while cost data was collected from public sector salaries and health product price lists. Average cost per treatment pathway was disaggregated according to TB treatment service delivery components (staff, drugs, TB diagnostic tests, other laboratory tests, radiology, electrocardiogram test, overheads, and equipment) and expressed in USD currency. Using the normative approach, the average treatment cost per PHC outpatient was estimated at $1,801, compared to $1,543 under the positive approach. Drugs and staff were key cost drivers, contributing 36% and 34%, respectively, under the normative approach, and 43% and 39% under the positive approach. For outpatients receiving treatment at TB focal points, average cost per client was estimated at $2,074 normatively. Treatment cost per hospitalised patient transferred to a TB focal point to continue treatment as outpatient was $4,361 normatively and $4,112 for PHC transfer. Our analysis consistently indicates lower provider-cost estimates for PHC-based outpatient care compared to outpatient care at the TB focal point and inpatient-to-outpatient treatment continuation at PHC. Differences between guideline-based and implementation-based costing highlighted gaps in routine care data.

## INTRODUCTION

In 2023, South Africa reported an estimated 270,000 people to have developed tuberculosis (TB), with 5% (13,000) diagnosed with drug-resistant TB (DR-TB)^[1]^. Despite accounting for a relatively small proportion of TB diagnoses, DR-TB places a disproportionate financial burden on the health system due to the higher costs and resource requirements associated with its diagnosis and treatment^[2] [3] [4]^. To address the cost burden of DR-TB on the national TB programme, the South African Department of Health (SA NDoH) updated the DR-TB clinical guidelines in September 2023, aligning with the World Health Organization’s (WHO) recommendations for shorter treatment regimens and decentralised care of rifampicin resistant, multi-drug resistant, and pre-extensive drug resistant tuberculosis^[5]^. This included the introduction, in September 2023, of a shorter (6-month), all oral second-line drug regimen comprising bedaquiline, pretomanid, linezolid, and levofloxacin, together referred to as BPaL/L^[5]^, replacing the previous 9-month regimen involving a relatively higher pill burden and several injectable drugs^[5]^. The decentralised model of care proposed in the guidelines for the roll-out of BPaL/L was intended to improve client access to care, reduce time to treatment initiation, and shift care reliance from hospitals to primary health care facilities, in efforts to further reduce the cost of DR-TB management^[6] [7]^.

Prior to the official roll-out of BPaL/L, a BPaL clinical access programme was launched in 2020 to assess its safety and effectiveness in real-world programmatic settings^[8] [9] [10]^. Alongside this programme, costs and cost-effectiveness studies were conducted comparing BPaL to the previous standard short oral regimen (SSOR) and standard long oral regimen (SLOR) from a provider perspective^[11]^. The study found the cost of BPaL was the same as SSOR; however, it was more cost effective given its higher treatment success rate (90%)^[11]^. Given that this study was conducted in a controlled and resource-intensive trial setting which may not reflect routine clinical practice, we set out to estimate and compare the average public provider cost per client completing BPaL/L post the implementation of the new DR-TB clinical guidelines under routine care. Costs were analysed using normative and, where feasible, positive costing approaches along 2 care-pathways: 1) continuous outpatient care at a primary health care (PHC) facility or TB focal point; and 2) initiation as inpatient at a hospital followed by outpatient treatment continuation at PHC or TB focal point.

## METHODS

### BPaL/L programme in South Africa

During the time of this analysis, BPaL/L was the official DR-TB treatment regimen for 2 years in South Africa. The department of health added levofloxacin as the fluoroquinolone of choice to the BPaL regimen in order to expand the regimen’s effectiveness and prevent the emergence of further drug resistance^[5]^. In routine care, patients could either initiate treatment as an outpatient at community health centres (CHCs), which are an integral part of the primary healthcare (PHC) system, or hospital TB focal points, or be initiated on treatment during hospital admission, with care continued on an outpatient basis at either a TB focal point or CHC^[12] [13]^.

A patient’s treatment initiation and care-pathway is often indicative of their health condition. Patients who initiate BPaL/L as outpatient at either the CHC or hospital TB focal point are usually stable and ambulatory^[5]^, while patients who initiate treatment as inpatient at the hospital level often do so following late diagnosis or clinical deterioration, which may be accompanied by severe anaemia (haemoglobin levels below 8g/dL), among other clinical complications. At baseline, all patients with a DR-TB diagnosis start BPaL/L, and depending on the outcome of their genotypic and phenotypic drug susceptibility testing (DST) results, which identify the TB drugs to which the organism is resistant, will either continue BPaL/L, stop the fluoroquinolone drug (levofloxacin) and continue on a BPaL 3-drug regimen, or switch to an individualised regimen^[5]^.

### Cost analysis

Costs were estimated by multiplying total resources utilised over the course of treatment by the unit cost of the resource. We estimated the average cost per patient successfully completing BPaL/L from a public provider perspective using a bottom-up ingredient-based costing of TB diagnostics (GeneXpert, sputum smear and culture, and drug susceptibility testing (DST)), labs, drugs, radiology, ECGs, staff, equipment, and overheads. Inpatient and outpatient costs were reflected separately to capture differences in resource use at different levels of care. The cost of drugs was estimated using the unit cost per BPaL/L drug and the corresponding quantity consumed over the course of 6-month treatment sourced from the public sector master health product list and the DR-TB guidelines respectively. Staff costs were a function of staff time per activity multiplied by wage per minute using the 2025 public sector salary scales. Staff time for each activity was approximated based on stakeholder interviews with clinicians and DR-TB programme managers. The costs of bacteriological and other laboratory evaluations were based on the 2023 National Health Laboratory Services (NHLS) price list. While the costs of radiology and ECG were sourced from the 2025 Uniform Patient Fee Schedule, the means-tested billing system used in the South African public sector^[15]^ . To estimate equipment and overhead costs, we used facility expenditure records and headcount data from 2 PHCs in the City of Johannesburg and 1 tertiary hospital in the North West province. For outpatients accessing care at the TB focal points, the per-patient overhead costs were estimated by calculating the expenditure share of the DR-TB unit out of the total hospital expenditure. At the inpatient level, we estimated the cost of inpatient care using the average cost per patient day equivalent (PDE) of tertiary hospitals in the same district as the hospital we included. Cost per PDE is defined as the average daily rate per patient treated adjusted for both inpatient and outpatient care. We used the 2023/24 cost per PDE sourced from the District Health Barometer and inflated it to 2025 prices^[16]^ .

All costs were expressed in 2025 prices and converted from South African Rand (ZAR) to United States Dollars (USD) at the 2025 period average exchange rate of 18.60 ZAR to 1 USD.

### Costing approaches

We estimated resources used for the duration of treatment using two approaches a) a normative framework to establish costs based on resources prescribed in the DR-TB treatment guidelines, and b) a positive framework that measures actual resource use in routine service delivery, assuming that the difference in the results of both approaches would illustrate the extent of guideline fidelity in real practice^[14]^.

For the normative approach, the amount of resources accruing to a single patient during the 6-month treatment course was based on the routine monitoring schedule from the national DR-TB treatment guidelines **(Table 1)**^[5]^. Inpatient resource use was assumed to be 14 days per admission, based on interviews with service providers.

**Table 1:** Monitoring schedule for patients on BPaL/L 6-month regimen from DR-TB treatment guidelines^[5]^.

| ***Examination*** | ***Baseline*** | ***Week 2 follow-up*** | ***Monthly monitoring*** | ***End of treatment*** | ***Post treatment*** |
|---|---|---|---|---|---|
| ***Clinical evaluation*** |  |  |  |  |  |
| *Clinical assessment* | X | X | X | X | X |
| *Psychosocial assessment* | X | X | X | X | X |
| *Weight/BMI* | X | X | X | X | X |
| *Performance status* | X |  | X |  |  |
| *Peripheral neuropathy screening* | X | X | X | X |  |
| *Visual acuity and colour discrimination screening* | X | X | X | X |  |
| *Assessment and follow-up of adverse events* | X | X | X | X | X |
| *Outcome consultation* |  |  |  | X | X |
| ***TB diagnostics*** |  |  |  |  |  |
| *Sputum smear and culture* | X | X | X | X | X |
| *Sputum drug susceptibility testing (DST)* | X |  | X if smear or culture positive |  |  |
| *Other samples (smear/culture/DST)* | X |  | X if smear or culture positive |  |  |
| ***Radiology, ECG and other laboratory tests*** |  |  |  |  |  |
| *Chest X-ray* | X |  |  | X | X |
| *ECG* | X | X | X | X |  |
| *Full blood count* | X | X | X | X |  |
| *Liver function test (AST, ALT, and bilirubin)* | X | X | X | X |  |
| *Serum electrolytes* | X |  |  |  |  |
| *Urea, creatinine* | X |  |  |  |  |
| *Pregnancy test* | X |  |  |  |  |
| *HIV/HBV/HCV tests* | X |  |  |  |  |
| *HBV/HCV (antibody test)* | X |  |  |  |  |
| *BSL/HbA1c* | X |  |  |  |  |

For the positive approach, we analysed actual laboratory and other diagnostic resources used data, in the public sector’s electronic drug-resistant TB registry (EDRWeb), which covered the number of TB tests, other laboratory tests, and chest x-rays used per patient. We included all adults (≥18 yrs) initiating BPaL/L between September 2023 and May 2024. In total, data from 1,534 patients, 395 initiating treatment at PHC level and 1,139 at hospital level, was used to estimate the average diagnostic resource use. Due to a conflation of inpatient and outpatient hospital level data in EDRWeb, we were unable to quantify any other resources used based on this source. We assumed the same length of stay as in the normative approach for inpatient resource use.

### Ethics

The study protocol was approved by the University of the Witwatersrand’s Human Research Ethics Committee (Medical) (Protocol M210434).

## RESULTS

### Cost of DR-TB treatment - initiation as outpatient

In the outpatient care-pathway, the average cost per client completing BPaL/L varied by facility type and the costing approach applied **(Table 2)**. At the PHC level, the average cost per client was estimated at $1,801 and $1,543 using the normative and positive costing approaches respectively. In both approaches, costs were largely driven by drugs and staff, followed by TB diagnostics (17%) for normative approach and other laboratory tests (11%) for positive approach. At the TB focal point, the average cost per client was only estimated using a normative approach due to the conflation of inpatient and outpatient hospital level data in EDRWeb. The average cost per client was estimated at $2,074, with staff (44%), drugs (32%), and TB diagnostics (15%) accounting for the largest share of the treatment cost. The per capita costs of equipment and overheads were estimated at $0.10 and $0.68, respectively.

**Table 2:** Average cost per outpatient receiving BPaL/L under the outpatient care-pathway and % of total average cost (2025 USD)

| **Cost category** | **PHC<br>(normative approach)** |  | **PHC<br>(positive approach)** |  | **TB focal point<br>(normative approach)** |  |
|---|---|---|---|---|---|---|
| Drugs | \$656 | 36% | \$656 | 43% | \$656 | 32% |
| Staff | \$604 | 34% | \$604 | 39% | \$906 | 44% |
| TB diagnostic tests | \$303 | 17% | \$59 | 4% | \$303 | 15% |
| Other laboratory tests | \$144 | 8% | \$164 | 11% | \$144 | 7% |
| Radiology | \$46 | 3% | \$0.2 | 0.01% | \$46 | 2% |
| ECG | \$18 | 1% | \$30 | 2% | \$18 | 1% |
| Overheads | \$27 | 1% | \$27 | 2% | \$0.7 | 0.03% |
| Equipment | \$3 | 0.2% | \$3 | 0.2% | \$0.1 | 0.005% |
| **Average cost per client** | **\$1,801** | **100%** | **\$1,543** | **100%** | **\$2,074** | **100%** |

### Cost of DR-TB treatment - initiation as inpatient and continuation as outpatient

The inpatient care pathway involves clients who initiate BPaL/L during a short hospital stay (of on average 14 days) and are then discharged to continue treatment as outpatient at either the TB focal point or the PHC **(Table 3)**. The average cost per client in the TB focal point scenario was estimated at $4,361. The cost of a 14-day hospital admission was estimated at $2,750 based on a cost per patient day equivalent of $196, while the estimated outpatient component was $1,611 after excluding the cost of the initial 14 days that would have been incurred as inpatient from the cost of outpatient TB focal point in **Table 2**.

**Table 3:** Average costs per inpatient initiating BPaL/L in hospital and continuing as outpatient (2025)

| ***Cost category*** | **TB focal point<br>(normative approach)** |  | **PHC<br>(normative approach)** |  |
|  | **Cost (USD)** | **%** | **Costs (USD)** | **%** |
|---|---|---|---|---|
| **Outpatient costs** |  |  |  |  |
| Staff | \$798 | 18% | \$526 | 13% |
| Drugs | \$504 | 12% | \$504 | 12% |
| TB diagnostic tests | \$216 | 5% | \$216 | 5% |
| Laboratory tests | \$52 | 1% | \$52 | 1% |
| Radiology | \$31 | 1% | \$31 | 1% |
| ECG | \$9 | 0.2% | \$9 | 0.2% |
| Overheads | \$0.56 | 0.01% | \$2 | 0.05% |
| Equipment | \$0.08 | 0.002% | \$22 | 0.5% |
| **Average outpatient cost** | **\$1,611** | **37%** | **\$1,362** | **33%** |
| **Average inpatient cost** | **\$2 750** | **63%** | **\$2 750** | **67%** |
| **Total average cost per patient** | **\$4,361** | **100%** | **\$4,112** | **100%** |

*Note: All outpatient cost category line items relate to the outpatient continuation pathway. The inpatient cost, based on a 14-day stay, is reported separately as an aggregate cost per patient of \$196 per patient day equivalent*

In the PHC scenario, the average cost per client was estimated at $4,112. The outpatient component accounted for 33% of the total average cost and was estimated as a proportion of the normative, PHC average cost per client in Table 2. While the inpatient component accounted for 67% of the total average cost per client estimated using the same assumptions applied in the inpatient cost of the TB focal point scenario.

In both the outpatient continuation scenarios, the inpatient costs were key cost drivers accounting for 67% and 63% of the total average costs in the PHC and TB focal point settings respectively.

## DISCUSSION

In our analysis of the cost of DR-TB care in South Africa post BPaL/L implementation, we found that accessing DR-TB care on an outpatient basis at a PHC facility is 59% cheaper normatively compared to receiving care through the inpatient-outpatient treatment continuation pathway ($4,361). At the TB focal point, the normative cost of outpatient care ($2,074) is 52% lower than the cost of care delivered through the inpatient-to-outpatient treatment continuation pathway ($4,112). The higher cost of care in the inpatient hospital setting was largely driven by in-patient care and doctor-led treatment initiation and care, while the lower cost of care at the PHC level was largely due to nurse-led treatment initiation and care. The same finding, type of provider influencing treatment costs, also explains why, at the outpatient level, the normative cost of care at PHC level ($1,801) was 13% lower than the cost of outpatient care provided at TB focal points ($2,074). Notably, the 17% cost differences between our normative ($1,801) and positive ($1,543) costing of the outpatient care pathway highlights slight deviations from clinical guidelines, with less use of TB tests (cultures and DST on sputa and other samples), ECGs and chest x-rays, and more use of other laboratory tests, in routine care than stipulated in the guidelines.

The primary objective of introducing BPaL-based regimens was to shorten and reduce the cost of second-line TB treatment. This is reflected in our estimates, which are considerably lower than previously reported costs of DR-TB treatment in South Africa before the implementation of BPaL. A 2013 study by Pooran et al. estimated the cost of DR-TB treatment at US$5,930 for outpatient care^[17]^. Another study by van Rensburg et al. (2019) estimated the cost of decentralised DR-TB care under the inpatient-outpatient continuation pathway using a positive costing approach comparable to that employed in our analysis^[4]^. They estimated the average cost per client completing treatment at $4,176, comprising inpatient and outpatient components of $1,038 and $3,138 respectively^[4]^.

Leading up to the revision and implementation of RR-TB clinical guidelines in 2023, Masuku et al. (2025) estimated costs of a successful DR-TB treatment using various BPaL regimens in South Africa and the Philippines by simulating the impact of different roll-out strategies on budgets and treatment outcomes^[18]^. The reported cost per successful treatment outcome in the study, US$1,987 for South Africa and US$1,913 for the Philippines, was estimated using costs from the 2020 Clinical Access Programme^[18]^. Both the South African and Philippines estimates were derived using the same methodology as our analysis, minus treatment outcomes, and yielded comparable costs per outpatient treated using a normative costing approach ($1,801). The differences in costs of TB diagnostics and other labs (10%) and drugs (19%) were marginal, whereas larger differences were observed for staff (35%), equipment (100%), and overheads (441%). In another study by Sweeney et al. (2022), the average cost per client of BPaL-based regimens, expressed in 2019 USD, varied across middle- and upper-middle-income countries^[19]^ . The estimated costs in the Philippines ($1,125) and India ($906), both middle-income countries, were lower than the estimates from our analysis and Masuku et al. (2025)^[19]^ . In contrast, the average cost per client in Georgia, an upper-middle-income country, was considerably higher, at $3,287^[19]^ .

Our cost of inpatient care with outpatient continuation at the TB focal point ($4,361) and PHC ($4,112) is similarly comparable to estimates by Evans et al. (2024) who estimated the cost of delivering BPaL through a clinical trial programme using a mixed inpatient-outpatient care pathway at $4,643^[11]^.

The results of our analysis should be interpreted alongside several limitations. First, differences between guideline-based (normative) and implementation-based (positive) costing in the outpatient care-pathway highlight gaps in routine care but also routine care data collection practices. The average resource-use per client in EDRWeb is under-reported for TB diagnostics and especially for chest x-ray CAD (radiology), which according to the DR-TB treatment guidelines and several studies is supposed to be conducted routinely at baseline and end of treatment to screen for active TB^[20] [21]^. The persistent challenge of data gaps in EDRWeb is widely documented in literature, and improvements will lead to accurate future cost estimates^[22]^. Second, our care-pathway algorithm does not represent all possible treatment initiation and continuation scenarios. We did not consider a scenario where a client initiating treatment as outpatient at the PHC level experiences side effects from BPaL/L (i.e. anaemia) and requires hospitalisation because there was no data on the prevalence of this pathway. Additionally, our estimates are representative of patients who start and complete BPaL/L without switching to other regimens, which is not reflective of regimen changes triggered by resistance to any of the BPaL/L drugs. Further research is needed to evaluate the average cost of a DR-TB care continuum characterised by a switch in treatment regimens. Third, we used the cost per patient day equivalent of the DKK district in the North West province to estimate the cost of a 14-day hospital stay, given that the available EDRWeb data did not allow us to reliably distinguish between inpatient and outpatient treatment initiation at the hospital level, which prevented accurate quantification of hospital resource use. However, this crude estimate may introduce bias because cost per PDE is location-specific and does not adequately reflect geographical variations in the cost of health service delivery across provinces. Similarly, the source of overhead costs might not represent overheads in rural settings. Lastly, the staff time estimates derived from interviews may be subject to bias, as they rely on healthcare providers’ subjective recall rather than objective measurements obtained through time-and-motion studies.

## CONCLUSION

Our analysis showed that PHC-based outpatient care is cheaper than outpatient care at the TB focal point and half as cheap as inpatient-to-outpatient treatment continuation at PHC. The estimated costs represent routine DR-TB care using short treatment regimen under programmatic conditions, as opposed to clinical trial settings which are characterised by controlled environments and intensive resource use. Although DR-TB represents a small proportion of TB cases in South Africa, inpatient treatment remains the biggest cost driver of national TB expenditure. Our results show that decentralised DR-TB care is cheaper than initiation in the ward, highlighting the importance of scaling-up PHC-based outpatient DR-TB services and earlier case-finding, for example through targeted Universal TB Testing (TUTT) which is currently rolled out and could reduce the proportion of TB cases presenting late, including those with drug resistance. The costs estimated here could be used to inform national and provincial budgeting and resource allocation for DR-TB programme as well as future economic evaluations, including of interventions aimed at earlier TB diagnosis and treatment initiation.

## Data Availability

All data supporting the study findings are included in the manuscript and its supplementary materials. The full dataset is available from the corresponding author on reasonable request, subject to approval from relevant ethics committee and data custodians.

## ACKNOWLEDGEMENTS

This work was supported by the Gates Foundation grant no. INV-063625, “Modelling to support HIV and TB policy in SA” (Project Linganisa). The conclusions and opinions expressed in this work are those of the authors alone and shall not be attributed to the Foundation. Under the grant conditions of the Foundation, a Creative Commons Attribution 4.0 License has already been assigned to the Author Accepted Manuscript version that might arise from this submission.

